# Neighborhood Social Cohesion and Immigrant Mortality

**DOI:** 10.64898/2026.12.20.26371079

**Authors:** Jose Mazariego, Mustafa Hussein

## Abstract

Immigrants in the United States (US) experience lower mortality than the US-born. The role of neighborhood social processes in sustaining or eroding this mortality ‘advantage’ remains unclear. This study tests whether perceived neighborhood social cohesion (NSC) contributes to immigrants’ lower mortality, and whether the association between NSC and mortality differs across immigrant groups. We analyzed the 2013-2018 National Health Interview Survey-Linked Mortality Files (follow-up through 2019; median 5 years). NSC was measured using a validated 4-item scale and standardized as a z-score. We estimated mortality associations with immigration status and NSC using Poisson models with person-time offsets in a formal causal mediation framework. Naturalized citizens and non-citizens had 24% and 31% lower mortality than the US-born, respectively, but lived in less cohesive neighborhoods. One-standard-deviation higher NSC was associated with lower mortality uniquely among non-citizens. Mediation estimates similarly suggest greater mortality with lower NSC among non-citizens, suppressing their mortality advantage by 1.75% relative to the US-born. Lower NSC appeared paradoxically protective among naturalized citizens, accounting for 2.63% of their lower mortality relative to the US-born. These findings support a mechanistic role for NSC in shaping immigrants’ survival, especially as residential social environments interact with their health capital and assimilation experience post-arrival.

## Introduction

The United States (U.S.) is home to more immigrants than any other country in the world with an estimated 51.9 million immigrants, making up 15.4% of the population (Kramer & Passel, 2025). Despite their lower socioeconomic position and lower levels of access to healthcare, immigrants experience lower mortality and morbidity than their U.S-born counterparts (Markides & Coreil, 1986; Markides & Eschbach, 2011; Zheng & Yu, 2022, 2025). Some of the existing studies attribute immigrants’ mortality ‘advantage’ to better dietary habits, cultural practices, genetic factors, and lower levels of acculturation (Borrell & Markides, 2024; Markides & Rote, 2019), while others consider the role of selective return migration among less healthy immigrants, so called “salmon bias,” and how it might underestimate mortality among sicker and older immigrants (Arenas et al., 2015; Palloni & Arias, 2004; Sheftel, 2023; Turra & Elo, 2008).

Research on neighborhood context and health has shown that living in areas with high concentration of immigrants, often described as ethnic enclaves, is associated with better health and may extend this advantage overtime (Diez Roux & Mair, 2010; Shen et al., 2025). However, living in an enclave does not necessarily translate into higher perceived neighborhood social cohesion (NSC) among immigrants (Almeida et al., 2009), which leaves the question on whether these protective effects operate through perceived NSC or other mechanisms. Evidence linking NSC to mortality is also limited and inconsistent, and it is particularly sparse for immigrants.

Among older Chinese-Americans, high levels of perceived NSC was associated with lower risk of mortality (Y. Jiang et al., 2023). Yet among Mexican immigrants, living in smaller and less established enclaves was associated with even lower mortality than in larger, more established communities (Fenelon, 2017), which contrasts the view that co-ethnic concentration protects health through greater levels of cohesion. Although there’s evidence that perceived cohesion promotes better self-reported health (Bjornstrom et al., 2013), mental health (Echeverría et al., 2008), and lower prevalence of unhealthy behaviors (Albrecht Soto & Santos-Lozada, 2025), there is limited research on the relationship of cohesion with mortality, especially by immigration status.

In this study, we provide direct tests of the contributions of NSC to immigrants’ mortality. Drawing on a nationally representative sample of U.S. adults from the National Health Interview Survey (NHIS), we test whether differentials in NSC levels among immigrant subgroups relative to their US-born counterparts account for their mortality differentials. In a formal causal mediation framework, we decompose the relationship between immigration status and mortality into components operating through NSC and components independent of it, while allowing NSC-mortality associations to differ by immigration status. We find that NSC accounts for a modest share of immigrants’ lower mortality; however, its association diverges across immigrant groups, with higher NSC predicting lower mortality only among non-citizens. We also find that living in less cohesive neighborhoods erodes non-citizens’ mortality advantage while higher NSC would decrease their mortality even further. For naturalized citizens, living in less cohesive neighborhoods appears paradoxically protective and explains a small portion of their mortality advantage. We provide potential explanations for these mechanistic patterns and discuss how residential social environments may interact with immigrants’ health capital and assimilation experience to shape their survival post-arrival.

The remainder of the article is organized as follows. First, we review the literature on the healthy immigrant effect, the role of neighborhood context in immigrant health, and research on perceived NSC. We then describe our data and analytic approach. The Results section presents our main findings, and the Discussion situates them within the broader literature on immigrant population health. We conclude with the limitations of the present study, its policy implications, and directions for future research.

## Background

### The Healthy Immigrant Effect

The healthy immigrant effect (HIE) has remained a focal point of research since Markides and Coreil (1986) first observed that Hispanics living in the U.S. experienced lower rates of morbidity and mortality despite their disadvantaged socioeconomic profiles (Markides & Coreil, 1986). This observation remained consistent in subsequent studies, leading scholars to coin this the *Hispanic paradox* (Borrell & Lancet, 2012; Borrell & Markides, 2024). However, recent evidence also points to an overall HIE whereby this phenomenon can also be observed among immigrants of other ethnicity/ancestry across most Western societies (Aldridge et al., 2018; Corlin et al., 2014; Elshahat et al., 2022; Palarino, 2021; Zheng & Yu, 2025).

Several hypotheses have been proposed and extensively studied as possible explanations of the HIE. One such hypothesis is selective migration, where those who emigrate are on average healthier and younger than their origin population and this may lead to better health at baseline than those born in their host countries (Feliciano, 2020; Ichou & Wallace, 2019; Riosmena et al., 2017). A competing hypothesis, the “salmon bias,” posits that the observed mortality is simply an underestimation of true mortality among immigrants as those with ill health may return to their country of origin, therefore deflating immigrant mortality counts in the host country and creating an artificial health “advantage” (Abraído-Lanza et al., 1999; Palloni & Arias, 2004). However, more recent studies suggest that although immigrants may return to their origin countries as a result of worsening health, this does not fully explain the HIE well into older age (Abraído-Lanza et al., 1999; Arenas et al., 2015; Di Napoli et al., 2021; Sheftel, 2023; Turra & Elo, 2008).

Scholars also suggest that immigrants’ lower levels of morbidity and mortality are short-lived and are only reflected in newly arrived immigrants (Abraído-Lanza et al., 2016; Riosmena et al., 2017). As immigrants remain in the U.S. for longer periods, their health diminishes due to increased acculturation or unhealthy assimilation (Abraído-Lanza et al., 2016; Gorman et al., 2010; Juárez et al., 2022). Explanations for the erosion of the HIE with longer residence has been attributed to assimilation to natives’ unhealthy diets and behaviors (Abraído-Lanza et al., 2016; Juárez et al., 2022), lack of healthcare insurance (Gorman et al., 2010), as well as experiences of discrimination (Borrell & Markides, 2024). Exposure to these negative factors may erode immigrants’ health capital and converge their health and survival prospects towards those of natives.

### Neighborhoods and Immigrant Enclaves

While much of the literature on the HIE has focused on individual-level explanations, a growing body of literature emphasizes the role of neighborhood context in shaping immigrant health outcomes (Cagney et al., 2007; Denney et al., 2018; Osypuk et al., 2009). Immigrants in the U.S. are residentially concentrated in ways that differ systematically from US-born populations, a pattern driven by a combination of structural and social processes. Residential segregation, which has been shaped by historical discriminatory policies, has long constrained the residential options available to minority and immigrant populations, sorting them into specific neighborhoods regardless of individual preferences (Iceland & Scopilliti, 2008; Massey, 1990; Nwankwo & Sudhinaraset, 2025). Beyond these structural constraints, newly arrived immigrants are often drawn to co-ethnic communities that have already been established as they can offer linguistic familiarity, social networks, and social resources (Viruell-Fuentes et al., 2012). The formation of immigrant enclaves is therefore a product of both structural constraints and community formation choices, a duality that has led to extensive debate on whether these processes preserve or erode immigrants’ lower morbidity and mortality.

Research on the effects of immigrant enclaves has yielded mixed results. Some studies suggest that residing in neighborhoods with higher concentration of immigrants, despite their socioeconomic disadvantage, is protective of adverse health outcomes including respiratory conditions, cancer, and mortality (Cagney et al., 2007; Denney et al., 2018; Shen et al., 2025). Among Mexican Americans, this protective effect has been coined the “barrio effect” and suggests that there are sociocultural advantages of residing in these neighborhoods (Eschbach et al., 2004). Others find that enclave residence is associated with poorer health outcomes, reflecting high concentration of poverty and residential segregation (Osypuk et al., 2009; White & Borrell, 2011). Additionally, evidence suggests that although areas with large shares of immigrants enclaves may have more inclusive policies, immigrants living in more economically constrained areas may experience higher levels of over-policing, racial discrimination, and immigration enforcement (Nwankwo & Sudhinaraset, 2025; Viruell-Fuentes et al., 2012). Heterogeneity in the health effects of immigrant enclaves may thus depend on broader sociopolitical contexts rather than neighborhood-level ethnic composition and social processes alone.

### Perceived Neighborhood Social Cohesion and Health

Perceived NSC can be described as the degree of trust, belonging, and mutual support that exists among people living in a specified geographic area (Albrecht Soto & Santos-Lozada, 2025; Echeverría et al., 2008). In general, higher levels of NSC are associated with better self-rated health, mental health, and lower prevalence of drinking and smoking behaviors (Albrecht Soto & Santos-Lozada, 2025; Bjornstrom et al., 2013; Echeverría et al., 2008). Evidence also suggests that NSC protects against chronic disease incidence and mortality (Callahan et al., 2026; Diez Roux & Mair, 2010; Hussein et al., 2018; Zhang et al., 2026). The mechanisms linking NSC to health include social support and health-promoting resources (Bjornstrom et al., 2013).

Although immigrants tend to maintain strong co-ethnic social ties, research suggests that these networks do not necessarily translate into higher perceived NSC. Foreign-born Latinos, for instance, report higher levels of social and family support, yet report lower levels of cohesion (Almeida et al., 2009), and residing in immigrant enclaves does not necessarily produce more cohesive neighborhoods (Guo et al., 2023; Viruell-Fuentes et al., 2013). This disconnect likely reflects the distinction between bonding social capital – the tight-knit ties within individuals’ own family and friend circles– and bridging social capital – greater interaction with those from different demographics that can create neighborhood-level trust and cohesion (Saadi et al., 2023; Szreter & Woolcock, 2004).

Despite reporting lower cohesion, immigrants who perceive their neighborhoods as more cohesive experience meaningful health benefits. For example, evidence shows that immigrants that report higher levels of cohesion also report better self-reported health (Bjornstrom & Kuhl, 2014), higher levels of screening for chronic conditions (Ali et al., 2020), better mental health (Almeida et al., 2011; Mamudu et al., 2024), and lower all-cause mortality (Y. Jiang et al., 2023). Whether immigration status differences in NSC explain any portion of the broader HIE, and whether the mortality benefit of higher cohesion differs across immigrant groups, remain open empirical questions, the focus of the present study.

In this article, we use a nationally representative sample of US adults to directly test the contribution of NSC to mortality differentials between immigrants and US-born adults, and to assess whether differentials in NSC by immigration status translate to differences in mortality. These analyses contribute nuanced evidence towards better understanding of the social basis of immigrant-US-born mortality gaps.

## Methods

### Data and Participants

We used US NHIS 2013-2018 data, linked to mortality records from the National Death Index through December 31, 2019, obtained through IPUMS NHIS (Blewett et al., 2025). The NHIS is an annual, cross-sectional, multi-stage probability sample survey that collects comprehensive health information from the US civilian noninstitutionalized population across the 50 states and District of Columbia. Because the NSC questionnaire was only administered to sampled adults between 2013 and 2018, our analysis was restricted to adult participants (18-84 years) who were eligible for mortality follow up, completed the NSC questionnaire, and had complete data on immigration status (nativity and citizenship). Since the NHIS top codes age at 85, we excluded 85-year-old respondents to avoid well-known bias in mortality at older age (Black et al., 2017). This eligible sample included 166,325 participants. Of those, the final analytic sample included 146,365 participants with complete data on study covariates; those with missing data were about 12% of the eligible sample. A flowchart of sample construction is provided in the online appendix (*Figure A1)*.

### Mortality

The outcome of interest was all-cause mortality. For each participant, we calculated follow-up time as the difference between the interview quarter and either the quarter of death or December 31, 2019. Exact dates of death are not available in the IPUMS public-use datafiles. Participants were followed up for a median of 5.0 years (interquartile range: 3.3, 6.0).

### Immigration Status

Immigration status was measured by combining participants’ self-reported birthplace (nativity) and citizenship status, into three categories: US-born (citizens), naturalized (foreign-born) citizens, and non-citizens. This categorization captures differences in levels of access to the social, economic, political, and health resources conferred by citizenship, including those related to neighborhood residence among the foreign-born population which would otherwise be masked by a simple US-born vs. foreign-born classification (Cadenas et al., 2023; Castañeda et al., 2015; De Trinidad Young et al., 2018). This also represents the most granular measure available since the NHIS does not collect detailed immigration status. While duration of US residence is available, the small cell sizes and rare mortality events in the foreign-born population limited its utility in this analysis. Nonetheless, our immigration status measure partly captures duration of residence since most naturalized immigrants have had to live in the US longer than non-citizens (85% v. 46% lived 15+ years, respectively, **Table 1**).

**Table 1.** Sample characteristics by immigrant status, National Health Interview Survey 2013-2018.

| **Characteristic** | **Immigration Status** |  |  |  |
|  | **US-Born**<br>n = 123,393 | **Naturalized**<br>n = 11,683 | **Non-Citizen**<br>n = 11,289 | **Total**<br>n = 146,365 |
|  | n (%) | n (%) | n (%) | n (%) |
|---|---|---|---|---|
| Crude Mortality Rate (per 1,000 PY) | 8.50 (0.16) | 5.97 (0.46) | 2.98 (0.33) | 7.81 (0.14) |
| Perceived Neighborhood Cohesion Score (4-16), Mean (SD) | 12.49 (2.67) | 12.15 (2.46) | 11.55 (2.65) | 12.38 (2.66) |
| Age, Mean (SD) | 45.90 (14.62) | 49.60 (12.00) | 40.10 (10.75) | 45.76 (14.19) |
| Age Group |  |  |  |  |
| 18-24 | 12,297 (13.81) | 488 (5.31) | 1,086 (10.73) | 13,871 (12.80) |
| 25-34 | 21,358 (18.36) | 1,501 (13.18) | 3,224 (18.70) | 26,083 (18.70) |
| 35-44 | 18,817 (16.09) | 2,204 (19.99) | 3,214 (17.46) | 24,235 (17.46) |
| 45-54 | 20,220 (17.29) | 2,411 (22.95) | 1,975 (17.88) | 24,606 (17.88) |
| 55-64 | 22,899 (17.25) | 2,228 (20.31) | 983 (16.83) | 26,110 (16.83) |
| 65-74 | 18,490 (11.64) | 1,877 (12.37) | 579 (11.08) | 20,946 (11.08) |
| 75-84 | 9,312 (5.55) | 974 (5.89) | 228 (5.26) | 10,514 (5.26) |
| Female | 66,945 (51.23) | 6,576 (52.25) | 5,877 (49.21) | 79,398 (51.15) |
| Race/Ethnicity |  |  |  |  |
| Non-Hispanic White | 90,809 (74.4) | 2,781 (25.00) | 1,220 (11.99) | 94,810 (64.52) |
| Non-Hispanic Black | 16,190 (12.03) | 1,101 (9.61) | 640 (6.20) | 17,931 (11.33) |
| Hispanic | 10,737 (9.46) | 4,477 (36.07) | 7,000 (60.92) | 22,214 (16.10) |
| Non-Hispanic Asian | 1,831 (1.44) | 3,159 (28.04) | 2,334 (20.15) | 2,334 (5.37) |
| Non-Hispanic American Indian/Alaska Native | 1,150 (0.75) | 22 (0.24) | 23 (0.26) | 1,195 (0.67) |
| Non-Hispanic Multiple/Other Race | 2,676 (1.92) | 143 (1.03) | 72 (0.48) | 2,891 (1.72) |
| Marital Status |  |  |  |  |
| Never Married | 30,710 (24.19) | 1,787 (13.70) | 2,577 (22.88) | 35,074 (22.88) |
| Married | 52,796 (51.27) | 6,529 (66.36) | 6,203 (61.94) | 65,528 (53.51) |
| Cohabitating | 7,985 (8.17) | 419 (3.95) | 828 (8.17) | 9,232 (7.88) |
| Separated/Divorced | 22,412 (4.58) | 2,023 (11.31) | 1,331 (7.99) | 25,766 (11.44) |
| Widowed | 9,490 (4.58) | 925 (4.67) | 350 (4.39) | 10,765 (4.39) |
| Family Size, Median (IQR) | 2 (1-3) | 3 (2-4) | 3 (2-5) | 2 (2-4) |
| Education |  |  |  |  |
| Less than High School | 12,468 (9.47) | 2,156 (16.11) | 4,473 (37.51) | 19,097 (12.38) |
| High School Degree | 31,434 (25.36) | 2,433 (20.44) | 2,335 (22.59) | 36,202 (24.69) |
| Some College | 41,632 (33.67) | 2,902 (24.74) | 1,700 (15.10) | 46,234 (31.34) |
| College Graduate | 24,245 (20.35) | 2,567 (24.04) | 1,511 (13.88) | 28,323 (20.15) |
| Professional Degree | 13,614 (11.15) | 1,625 (14.67) | 1,270 (10.92) | 16,509 (11.45) |
| Interview Not in English | 1,259 (1.25) | 2,423 (18.51) | 4,973 (42.79) | 8,655 (6.22) |
| Poverty |  |  |  |  |
| <100% FPL | 18,761 (11.90) | 1,895 (11.80) | 3,487 (26.23) | 24,143 (13.08) |
| 100-199% FPL | 23,547 (17.23) | 2,583 (21.13) | 3,534 (31.68) | 29,664 (18.77) |
| 200-299% FPL | 19,141 (15.00) | 1,794 (15.86) | 1,576 (15.01) | 22,511 (15.08) |
| 300-399% FPL | 15,701 (13.19) | 1,389 (12.32) | 838 (8.49) | 17,928 (12.73) |
| 400-499% FPL | 12,784 (11.07) | 1,029 (9.81) | 555 (5.31) | 14,368 (10.48) |
| 500%+ FPL | 33,459 (31.60) | 2,993 (29.09) | 1,299 (13.28) | 37,751 (29.86) |
| Employment, last week |  |  |  |  |
| Unemployed | 4,897 (4.24) | 409 (3.84) | 553 (4.80) | 5,859 (4.25) |
| Employed | 74,226 (63.46) | 7,312 (66.74) | 7,375 (66.37) | 88,913 (63.99) |
| Not in Labor Force | 44,270 (32.31) | 3,962 (29.42) | 3,361 (28.83) | 51,593 (31.76) |
| Years of Residence in Neighborhood |  |  |  |  |
| <1 Year | 16,000 (12.20) | 1,059 (8.09) | 2,195 (17.93) | 19,254 (12.30) |
| 1-3 Years | 26,287 (21.04) | 2,384 (19.49) | 3,596 (31.08) | 32,267 (21.73) |
| 4-10 Years | 30,741 (25.13) | 3,594 (32.28) | 3,487 (31.71) | 37,822 (26.32) |
| 11+ Years | 50,365 (41.63) | 4,646 (40.13) | 2,011 (19.28) | 57,022 (39.65) |
| Years of Residence in the U.S. |  |  |  |  |
| 0-4 Year | 0 | 100 (0.92) | 2,166 (19.37) | 2,266 (1.68) |
| 5-9 Years | 0 | 496 (4.78) | 1,846 (15.98) | 2,342 (1.75) |
| 10-14 Years | 0 | 1,009 (9.28) | 2,147 (18.21) | 3,156 (2.34) |
| 15+ Years | 123,393 (100) | 10,078 (85.02) | 5,130 (46.44) | 138,601 (94.23) |
| Medical Conditions |  |  |  |  |
| Diabetes | 15,781 (11.22) | 1,754 (13.86) | 1,012 (9.29) | 18,547 (11.3) |
| Cancer | 12,942 (9.34) | 707 (5.39) | 235 (1.87) | 13,884 (8.37) |
| Asthma | 18,148 (14.71) | 1,023 (8.16) | 667 (5.62) | 19,838 (13.37) |
| Hypertension | 43,040 (31.24) | 3,730 (29.04) | 1,983 (16.93) | 48,753 (29.86) |
| Stroke | 4,156 (2.77) | 298 (2.05) | 127 (1.10) | 4,581 (2.57) |
| Angina Pectoris | 2,663 (1.90) | 211 (1.46) | 99 (0.61) | 2,973 (1.75) |
| Heart Attack | 4,675 (3.12) | 285 (2.09) | 129 (1.13) | 5,089 (2.87) |
| Coronary Heart Disease | 6,256 (4.30) | 496 (3.54) | 225 (1.84) | 6,977 (4.03) |
| Chronic Bronchitis | 5,714 (4.10) | 300 (2.10) | 178 (1.33) | 6,192 (3.69) |
| Emphysema | 2,502 (1.62) | 110 (0.82) | 33 (0.18) | 2,645 (1.43) |
| Other Heart Conditions | 7,627 (5.81) | 412 (3.13) | 202 (1.60) | 8,241 (5.22) |
| Arthritis & Related Disorders | 34,189 (24.40) | 2,268 (17.72) | 879 (7.58) | 37,336 (22.41) |
| Number of Chronic Conditions, Mean (SD) | 1.15 (1.40) | 0.89 (1.22) | 0.49 (0.92) | 1.07 (1.36) |

Abbreviations: PY = Person-Years; SD = Standard Deviation; FPL = Federal Poverty Line; SE = Standard Error
Descriptive statistics are all survey weighted. All p-values represent comparisons relative the US-born and are < 0.01.

### Neighborhood Social Cohesion

NSC refers to the degree of social connectedness and trust within a neighborhood. The NHIS assessed NSC between 2013 and 2018 using a 4-item scale adapted from the Project on Human Development in Chicago Neighborhoods (Sampson et al., 1997). Participants responded on a 4-point Likert scale (definitely agree to definitely disagree) to the following four statements: (1) This is a close-knit neighborhood; (2) There are people I can count on in this neighborhood; (3) People in this neighborhood can be trusted; and (4) People in this neighborhood help each other out. The responses were reverse-coded and summed to a composite score (range 4-16; higher values indicating greater cohesion), which was standardized into a z-score (*μ* = 0, *σ* = 1) in the analytic sample.

### Baseline Covariates

Measures on demographics included age (10-year groups), sex, marital status, household size, language of interview, and self-reported race and Hispanic ethnicity. Socioeconomic indicators included levels of education (highest degree attained), income as a percentage of the federal poverty line, and employment status. We also measured neighborhood tenure based on self-reported number of years living in their current neighborhood. Finally, we included binary indicators for the following diagnosed medical conditions at baseline: diabetes, cancer, asthma, hypertension, stroke, angina pectoris, heart attack, coronary heart disease, chronic bronchitis, emphysema, other heart conditions, and arthritis (including rheumatoid arthritis, gout, lupus, or fibromyalgia) based on participants’ self-report of having been ever diagnosed by a physician.

### Analytic Strategy

To evaluate the associations between immigration status and all-cause mortality, we conducted a series of Poisson regression models sequentially adjusted for known and potential confounders, and reported estimates on both the multiplicative and the additive scale (Kjellsson et al., 2015). All models included the natural log of person-time as an offset and adjusted for year fixed effects to account for secular trends and varying follow-up time. *Model 1* establishes the base association between immigrant status and mortality, adjusted for demographic and socioeconomic confounders. Although socioeconomic measures (e.g., income, employment, education) may have been driven by immigration status, these variables are important predictors of mortality and, at least residually, of selective migration (Castañeda et al., 2015; Nielsen et al., 2013; Paat, 2013; Stringhini et al., 2017). *Model 2* further adjusts for baseline measures of (ever diagnosed) medical conditions; while these measures may have been driven by prior immigration status, e.g., through access to health insurance, they are also strong predictors of mortality and precede immigration status measured *at the time of survey* (Hill et al., 2021; Lee et al., 2024). We acknowledge that this approach risks overadjustment, however, insofar as these variables are partially consequences of immigration rather than confounders, our estimates will be conservative. *Model 3* further incorporates the NSC z-scores to provide initial (difference-method) tests of mediation of the immigration-mortality associations through NSC. This model also included neighborhood tenure as a control since residential stability has been linked to both perceived cohesion and mortality (Leviten-Reid & Matthew, 2018; Singh et al., 2023). Lastly, *Model 4* expands the initial mediation tests by adding interactions between immigration status and NSC to assess whether the NSC-mortality association differs by immigration status and whether such interaction further attenuates the immigration-mortality associations. We marginalize the latter over interactions in Model 4 to allow comparison to Model 3 estimates. Models 3 and 4 retain the same covariates as the prior models since residential sorting on demographic, socioeconomic, and health characteristics likely confound the NSC-mortality relationship and individuals with fewer resources and poorer health tend to reside in less cohesive neighborhoods (Diez Roux & Mair, 2010).

To formally test NSC mediation of the immigrant-US-born mortality gaps, we employed a causal mediation framework allowing for exposure-mediator interaction based on the potential outcomes framework (Nguyen et al., 2021; VanderWeele, 2016). In separate pairwise comparisons, we coded immigration status as (1) Naturalized (*a* = 1) versus US-born (*a* = 0), and (2) Non-citizens (*a* = 1) versus US-born (*a* = 0). The ‘Total Effect’ (TE) is decomposed into the Natural Indirect Effect (NIE) and the Natural Direct Effect (NDE). Following Imai et al (2010) and Nguyen et al (2022), we define *Y*(*a*, *m*) as the potential outcome if immigration status *A* were set to *a* and the mediator *M* (NSC z-score) were set to *m* in a series of counterfactual contrasts. The TE represents the average difference in mortality between each immigrant group and US-born counterparts, mediated through all mechanisms:

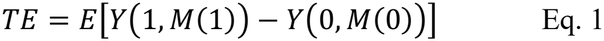

*M*(0) represents the value NSC would “naturally” take when immigration status is set to zero (i.e., set to US-born) where as *M*(1) represents the value of NSC when immigration status is ‘switched on’. The TE can be decomposed into its NDE and NIE components as follows:

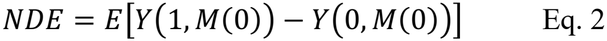

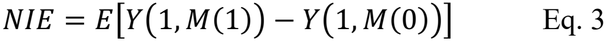

The NDE estimates the average direct effect of immigration status on all-cause mortality that does not operate through changes in NSC, hence *m* = *M*(0). The NIE captures the portion of the effect of immigration status on mortality that operates through NSC, i.e., attributable to NSC changes that naturally follow once immigration status changes, hence the contrast *m* = *M*(0) → *m* = *M*(1).

We also estimated the Controlled Direct Effect (CDE) of immigration on mortality when the mediator *M* is uniformly fixed at level *m*. Thus, rather than estimating the “natural” mechanistic contribution of NSC, the CDE(m) approximates intervention scenarios that set NSC to certain levels uniformly for the entire population (Nguyen et al., 2021):

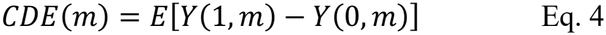

We calculated the CDE at the NSC mean (0 standard deviation [SD]) and at varying levels of the NSC z-score to assess how the mortality gap shifts under different hypothetical NSC-setting scenarios. This allows us to explore how immigrants’ mortality might respond to conditions that raise or reduce cohesion in neighborhood environments.

These formal mediation analyses involved estimation of the above counterfactuals and contrasts (Eqs. 1-4) using Poisson models with person-time offsets for mortality as well as linear models for NSC, adjusted for the sociodemographic and health confounders of immigration-mortality, NSC-mortality, and immigration-NSC associations. All analyses were conducted in Stata (Version 19.0, StataCorp, College Station, Texas), adapting model equations and code based on the -mediate- routine (StataCorp, 2025) to Poisson models with person-time offsets. Standard errors and 95% confidence intervals for all effects were estimated using nonparametric block bootstraps with 500 replications, accounting for NHIS complex survey design.

## Results

**Table 1** details characteristics of the study sample stratified by immigration status. Non-citizens were on average younger and more likely to be Hispanic (60.92%), married (61.94), poor (26.23), and to have a high school degree or less (60.1%), relative to the US-born. Naturalized citizens on the other hand were relatively older, less likely to be white, and more likely to be married and to have college or professional education. Both immigrant groups, especially non-citizens, had lower prevalence of most chronic conditions than the US-born.

We observed a crude mortality rate of 7.81 per 1,000 person-years (PY) in the full sample, with the highest rate among the US-born (8.50) and lowest among non-citizens (2.98) (**Table 1**). In **Figure 1**, both non-citizens and naturalized citizens had significantly higher survival probabilities than the US-born over follow-up time. We also find evidence of differences in neighborhood cohesion by immigration status, with the US-born reporting relatively *higher* mean (12.49) and a distribution of NSC scores consistently to the right of that for non-citizens (11.55) (**Table 1**, **Figure 2**). This is paralleled by shorter neighborhood tenure among non-citizens, almost half of whom lived in their current neighborhood for 3 years or less (**Table 1**). On the other hand, roughly 40% of naturalized and US-born citizens lived in their neighborhoods for 11 years or more compared to just 19% of non-citizens.

**Figure 1:**
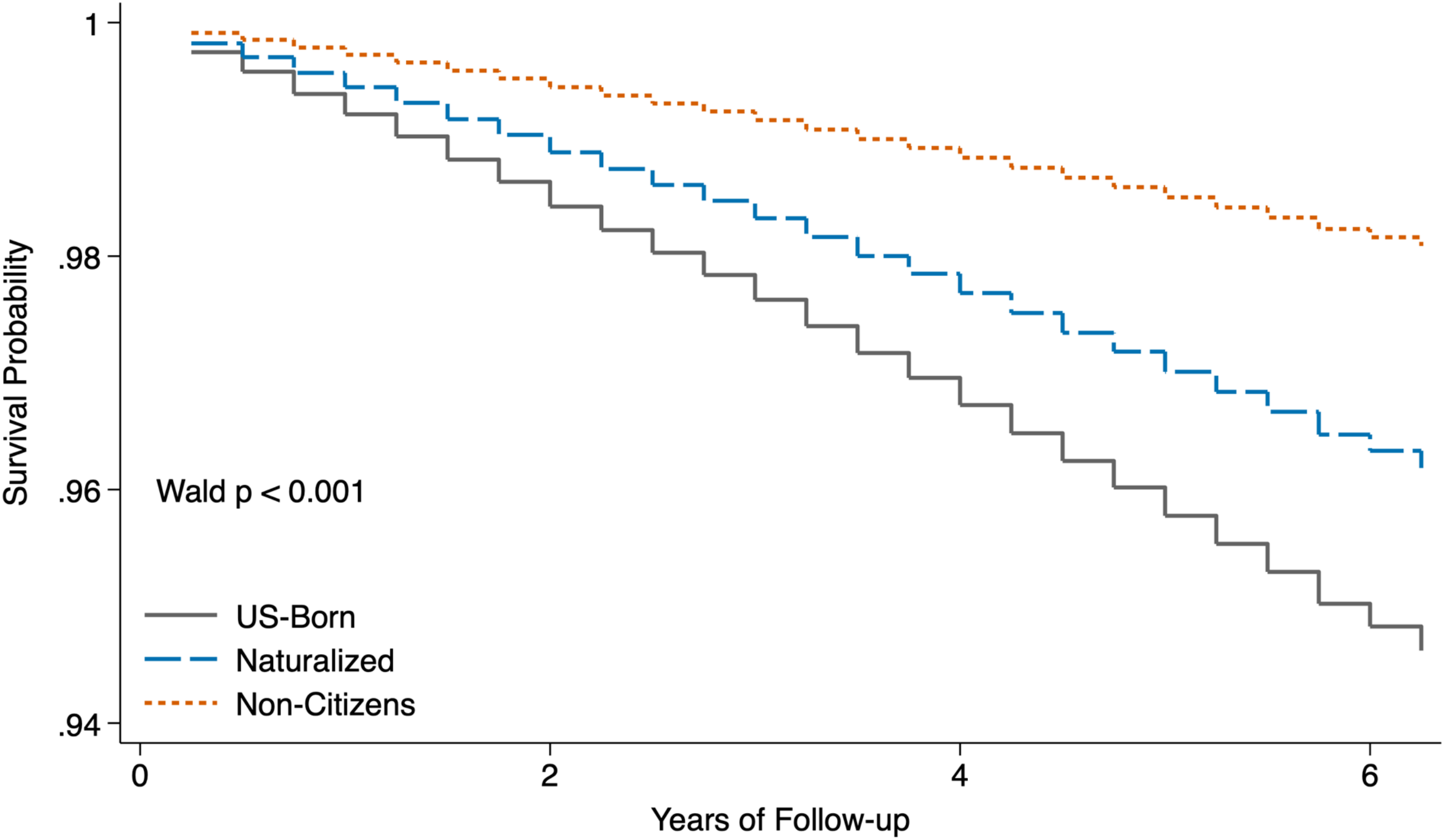
Survey-weighted observed survival curves by immigration status among US adults, NHIS 2013-2018

**Figure 2:**
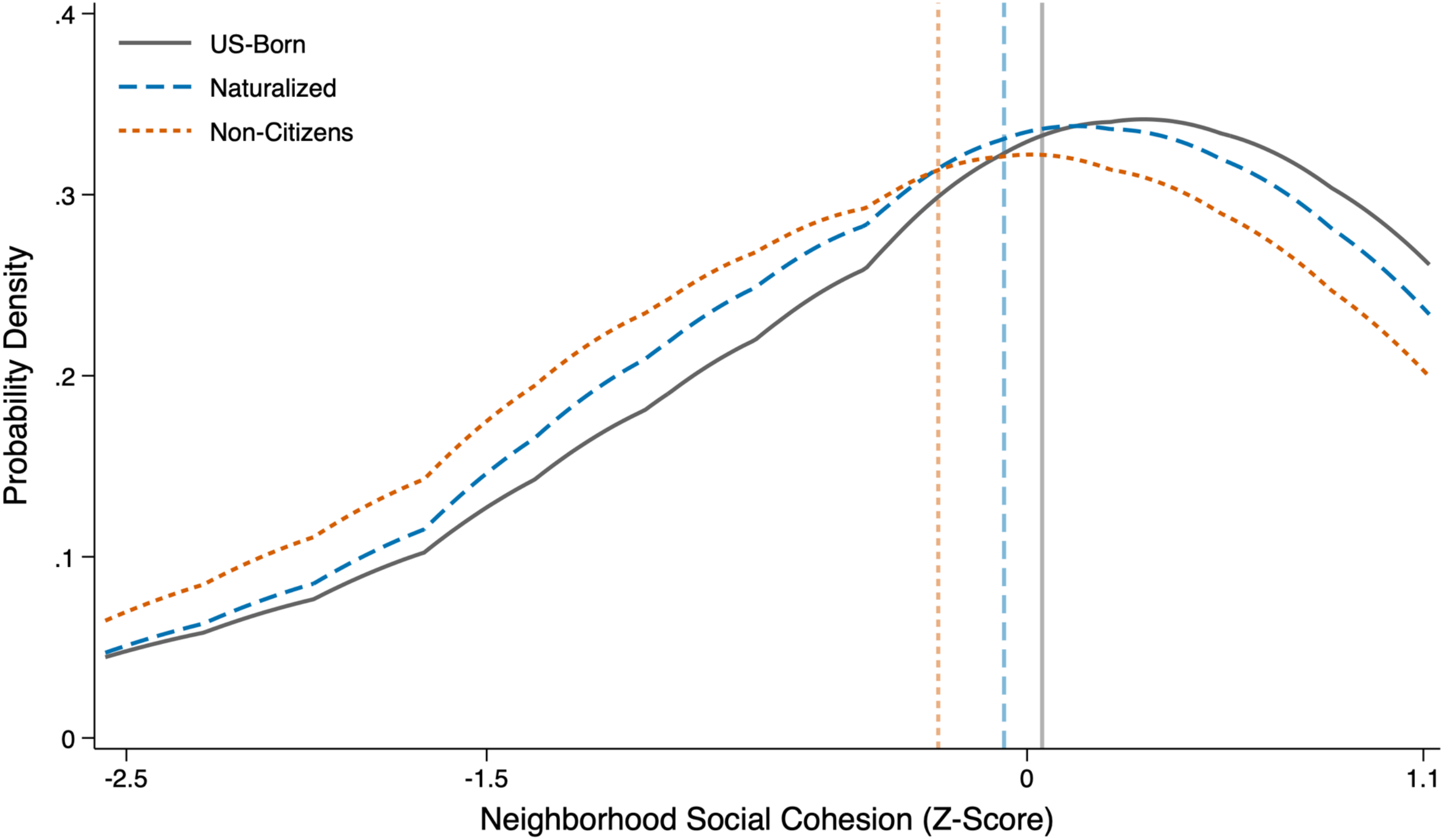
Observed (survey-weighted) distribution of perceived neighborhood social cohesion by immigration status, NHIS 2013-2018 Note: Vertical lines show group-specific means.

### Adjusted Associations

**Table 2** presents the adjusted mortality risk differences (MRD) (Panel A) and mortality risk ratios (MRR) (Panel B) associated with immigration status. Adjusting for baseline sociodemographic characteristics and year fixed effects (Model 1), we find that naturalized citizens had a 29% lower mortality (MRR = 0.71; 95% CI: 0.61, 0.84) and non-citizens had a 35% lower mortality rate (MRR = 0.65; 95% CI: 0.50, 0.83) compared to their US-born counterparts. These ratios correspond to MRDs of 2.39 and 2.96 fewer deaths per 1,000 PYs, respectively. Further adjusting for chronic conditions (Model 2) modestly attenuates these associations (to 24% and 31%, respectively), suggesting that the higher chronic disease burden among US-born only partially accounts for the observed mortality differences compared to immigrants.

**Table 2.** Associations of immigration status and neighborhood social cohesion with mortality, National Health Interview Survey 2013-2018.

| **Immigration Status** | **Model 1** |  | **Model 2** |  | **Model 3** |  | **Model 4** |  |
|---|---|---|---|---|---|---|---|---|
| ***Panel A: Mortality Rate Differences*** | *MRD* | 95% CI | *MRD* | 95% CI | *MRD* | 95% CI | *MRD* | 95% CI |
| US-Born | ref | ref | ref | ref | ref | ref | ref | ref |
| Naturalized | -2.39*** | [-3.41, -1.38] | -2.02*** | [-3.09, -0.94] | -2.03*** | [-3.11, -0.95] | -1.93** <sup>a</sup> | [-3.03, -0.83] |
| Non-Citizen | -2.96*** | [-4.35, -1.56] | -2.61*** | [-4.05, -1.17] | -2.68*** | [-4.10, -1.26] | -2.86*** <sup>a</sup> | [-4.30, -1.43] |
| NSC (1 SD) |  |  |  |  | -0.10 | [-0.39, 0.18] |  |  |
| NSC (1 SD) x US Born |  |  |  |  |  |  | -0.15 | [-0.46, 0.17] |
| NSC (1 SD) x Naturalized |  |  |  |  |  |  | 0.72 | [-0.16, 1.60] |
| NSC (1 SD) x Non-Citizens |  |  |  |  |  |  | -0.73<sup>†</sup> | [-1.55, 0.09] |
| ***Panel B: Mortality Rate Ratios*** | *MRR* | 95% CI | *MRR* | 95% CI | *MRR* | 95% CI | *MRR* | 95% CI |
| US-Born | ref | ref | ref | ref | ref | ref | ref | ref |
| Naturalized | 0.71*** | [0.61, 0.84] | 0.76** | [0.65, 0.90] | 0.76** | [0.64, 0.89] | 0.76** <sup>a</sup> | [0.65, 0.90] |
| Non-Citizen | 0.65*** | [0.50, 0.83] | 0.69** | [0.54, 0.88] | 0.68** | [0.53, 0.87] | 0.66**<sup>a</sup> | [0.51, 0.85] |
| NSC (1 SD) |  |  |  |  | 0.99 | [0.95, 1.02] |  |  |
| NSC (1 SD) x US Born |  |  |  |  |  |  | 0.98 | [0.95, 1.02] |
| NSC (1 SD) x Naturalized |  |  |  |  |  |  | 1.14<sup>†</sup> | [0.99, 1.30] |
| NSC (1 SD) x Non-Citizens |  |  |  |  |  |  | 0.89 | [0.76, 1.05] |
| ***Controls*** |  |  |  |  |  |  |  |  |
| Year Fixed Effects | Yes |  | Yes |  | Yes |  | Yes |  |
| Demographics | Yes |  | Yes |  | Yes |  | Yes |  |
| Socioeconomic | Yes |  | Yes |  | Yes |  | Yes |  |
| Medical Conditions |  |  | Yes |  | Yes |  | Yes |  |
| Years in Neighborhood |  |  |  |  | Yes |  | Yes |  |

<sup>†</sup>p<0.1; \*p < .05; \*\*p < .01; \*\*\*p < .001
MRD = Mortality Rate Difference; MRR = Mortality Rate Ratio; CI = Confidence Interval; NSC = Neighborhood Social Cohesion; SD = Standard Deviation
*Notes*: Estimates are derived from Poisson regression models with person-time offsets. MRDs (Panel A) are expressed as deaths per 1,000 person-years; MRRs (Panel B) are exponentiated coefficients.
Demographics include age, sex, race/ethnicity, language of interview, and household size. Socioeconomic status includes education, household income, and employment status. Medical conditions include self-reported diagnosed chronic conditions (diabetes, cancer, asthma, hypertension, stroke, angina, heart attack, coronary heart disease, chronic bronchitis, emphysema, arthritis, rheumatoid arthritis)
<sup>a</sup> Marginalized over the interactions and are therefore comparable with estimates from earlier models

Further adjusting NSC (and neighborhood tenure) in Model 3 and its interactions with immigration status in Model 4 does not materially change the immigration-mortality associations from Model 2, though the MRR and MRD for non-citizens slightly *strengthen* further away from the null. NSC itself, however, was not associated with mortality when modeled as a pooled effect across all groups (MRR = 0.99; 95% CI: 0.95, 1.02). This pooled effect, nevertheless, appears to mask meaningful heterogeneity which interactions capture in Model 4. Specifically, we find NSC uniquely associated with lower mortality among non-citizens (MRR = 0.89; 95% CI: 0.76, 1.05), but not among the US-born, and potentially with higher mortality among naturalized citizens (MRR = 1.14; 95% CI: 0.99, 1.30). **Figure 3** illustrates these differential associations by predicting adjusted mortality rates per 1,000 PYs across the observed range of NSC z-scores by immigration status, once again showing potentially lower mortality among non-citizens in more cohesive neighborhoods and the opposite among naturalized citizens. In highest-cohesion neighborhoods, non-citizens’ mortality diverges the farthest from their US-born counterparts whereas naturalized citizens’ mortality converges the most. These patterns are adjusted for duration of neighborhood residence.

**Figure 3:**
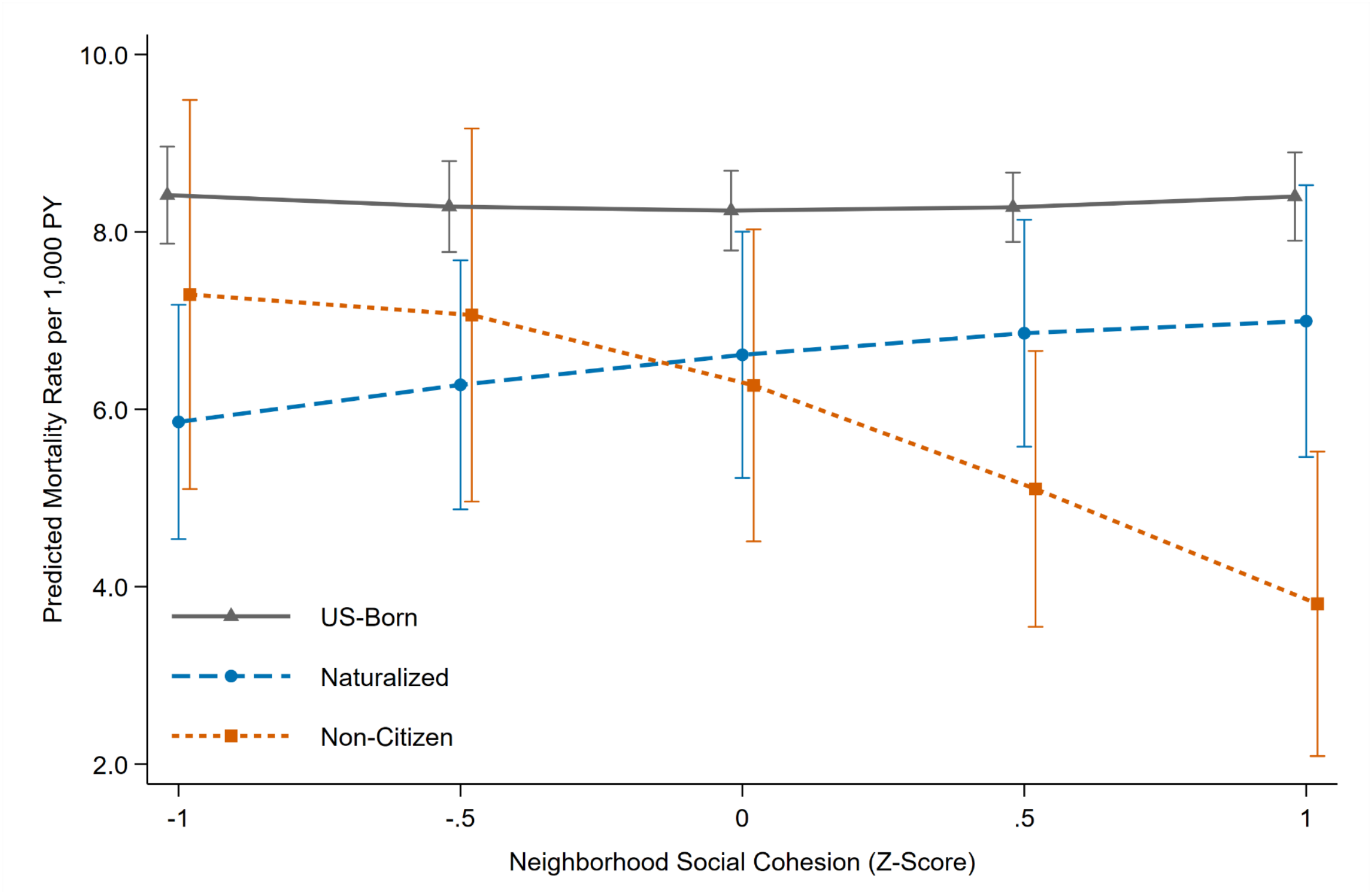
Adjusted predicted mortality rates per 1,000 person-years across observed levels of neighborhood cohesion by immigration status, NHIS 2013-2018 Note: Capped spikes show 95% confidence intervals. Estimates adjusted for age, sex, race/ethnicity, language of interview, household size, number of children, education, poverty, employment status, chronic conditions, and years of residence in neighborhood.

Sex-stratified analyses (Online Appendix Tables A1 and A2) showed similar patterns across men and women, with both groups retaining a significant immigrant mortality advantage, especially among women. However, the protective association between NSC and mortality among non-citizens appeared stronger among men (MRR = 0.85; 95% CI: 0.70, 1.04) than women (MRR = 0.92; 95% CI: 0.71, 1.18).

### Mediation Estimates

**Table 3** shows the formal mediation estimates of mortality by immigration status through NSC. The TE estimates of immigration status capture the adjusted ‘total’ mortality gap between each immigrant group and their US-born counterparts, mediated through all possible mechanisms, similar to Model 2 MRDs in **Table 2** (these difference-method estimates provide initial assessment of mediation and are expected to differ from the formal estimates with non-linear models and in the presence of exposure-mediator interactions (Z. Jiang & VanderWeele, 2015; VanderWeele, 2016). Non-citizens had 2.86 *fewer* deaths per 1,000 PYs (95% CI: -4.16, - 1.55) than their US-born counterparts. This negative gap (TE) was the sum of a positive NIE and a negative, larger NDE. The contribution of NSC to this gap (i.e., the NIE) was minimal, about 0.05 *greater* deaths per 1,000 PYs (95% CI: -0.00, 0.10) due to lower NSC given non-citizen status. This corresponds to -1.75% of the total mortality gap between non-citizens and the US-born, suggesting that living in less cohesive neighborhoods appears to statistically suppress (i.e., narrow) the gap by increasing non-citizens’ mortality risk. This is also reflected in the NDE (-2.90, 95% CI: -4.19, -1.61) which is marginally larger than the total effect, suggesting that non-citizens’ mortality would actually be larger if we account for their greater likelihood of living in less cohesive neighborhoods.

**Table 3.** Estimates of mediation of immigration-mortality associations via neighborhood social cohesion, National Health Interview Survey 2013-2018.

| **Immigration Status** | **Measure** | **Estimate** | **95% CI** |
|---|---|---|---|
| Naturalized | Total Effect (TE) | -2.66*** | [-3.86, -1.46] |
|  | Direct Effect (NDE) | -2.59*** | [-3.78, -1.40] |
|  | Indirect Effect (NIE) | -0.07 | [-0.15, 0.01] |
|  | Controlled Direct Effect, CDE(0) | -2.63*** | [-3.82, -1.43] |
|  | *% Mediated* | 2.63% |  |
| Non-Citizen | Total Effect (TE) | -2.86*** | [-4.16, -1.55] |
|  | Direct Effect (NDE) | -2.90*** | [-4.19, -1.61] |
|  | Indirect Effect (NIE) | 0.05 | [-0.00, 0.10] |
|  | Controlled Direct Effect, CDE(0) | -2.88*** | [-4.18, -1.58] |
|  | *% Mediated* | -1.75% |  |

\*p < .05; \*\*p < .01; \*\*\*p < .001
*Notes:* Estimates are per 1,000 person-year and adjusted for age, sex, race/ethnicity, language of interview, household size, education, poverty, employment status, chronic conditions, and neighborhood tenure. TE is the overall effect of immigration on mortality, NDE is the effect of immigration on mortality that is not through neighborhood social cohesion, and NIE is the effect of immigration on mortality that goes through neighborhood social cohesion. The reference group is US-Born for all estimates

Among naturalized citizens, the ‘total’ mortality gap was similar relative to US-born counterparts, -2.66 per 1,000 PY (95% CI: -3.86, -1.46). NSC’s contribution to this gap, however, operated opposite to non-citizens’. The NIE was small but negative (-0.07, 95% CI: -0.15, 0.01) such that the NDE was smaller than the total effect. Since naturalized citizens reported marginally lower NSC relative to the US-born and higher NSC was associated with slightly greater mortality in this group, lower NSC appears to account for a modest 2.63% of naturalized citizens’ mortality advantage. These mediation patterns were similar by sex, though much more pronounced among men than women (Online Appendix Tables A3).

Beyond these “natural” mechanistic patterns, we explore how immigrants’ mortality might respond to conditions that raise or reduce cohesion uniformly across neighborhoods by estimating ‘controlled direct’ mortality gaps (i.e., CDEs) set over the range of NSC scores observed in our sample (**Figure 4**). As with the initial estimates from interaction models (**Figure 3**), non-citizens had the fewest deaths relative to the US-born, -3.66 per 1,000 PYs (95% CI: -4.89, -2.44), at highest NSC (+1 SD) and a narrower gap, -1.96 per 1,000 PYs (95% CI: -3.87, -0.05), at low NSC (-1 SD). Once again, the opposite appeared true with naturalized citizens, whose mortality was closest to the US-born at highest NSC (-1.44 per 1,000 PYs; 95% CI: -2.84, -0.04) and farthest at lowest NSC (-3.72 per 1,000 PYs; 95% CI: -5.37, -2.06).

**Figure 4.**
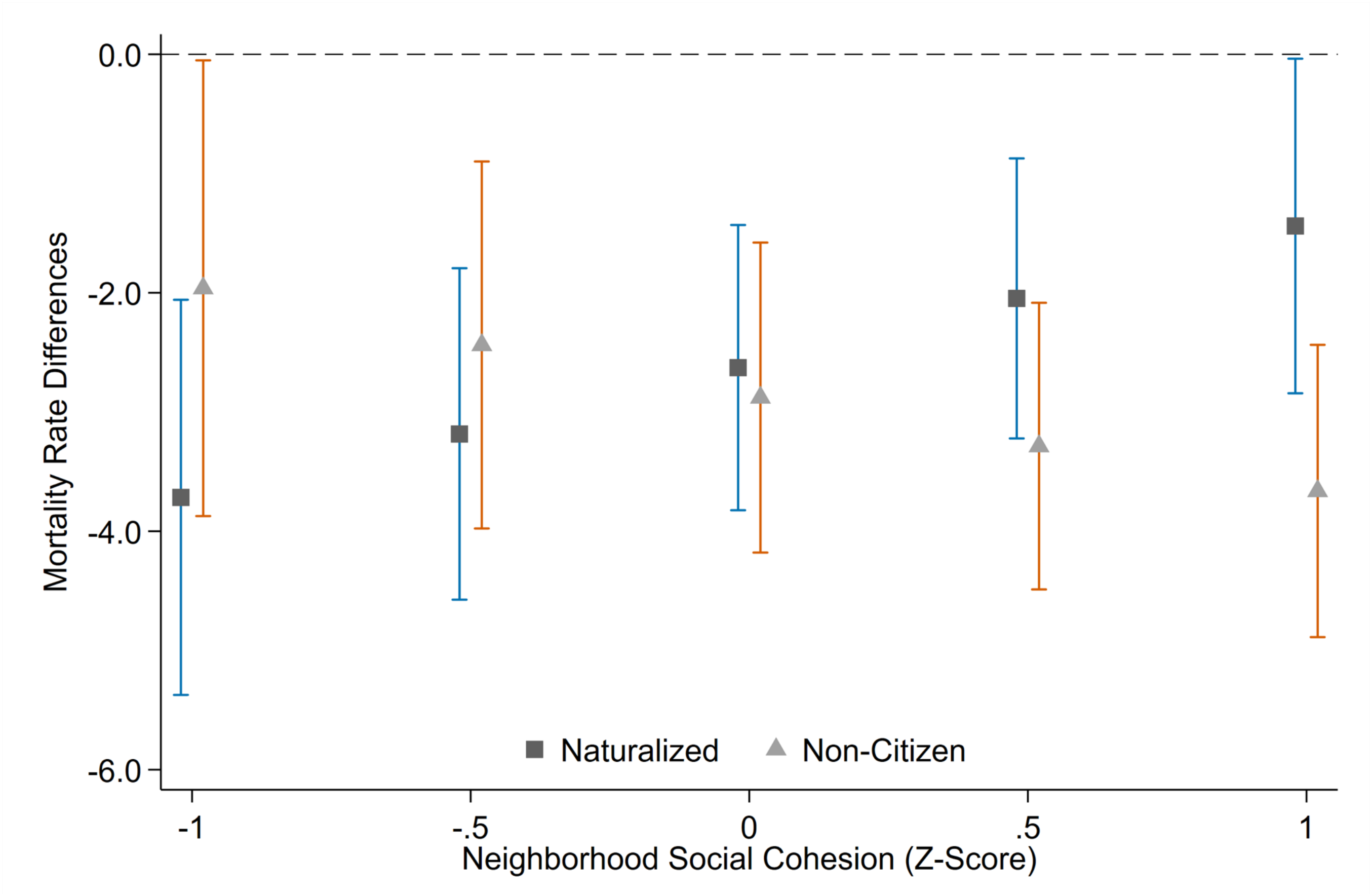
Controlled direct effects (mortality rate differences) of immigration status on mortality over a range of set levels of neighborhood social cohesion, NHIS 2013-2018

## Discussion

This study directly tests the contributions of perceived NSC to mortality differentials between immigrants and US-born adults and assesses the extent to which differentials in NSC by immigration status translate to differences in mortality. Overall, three sets of findings emerged from our analyses. First, we found a clear mortality advantage among naturalized and non-citizens over their US-born counterparts, consistent with existing evidence (Aldridge et al., 2018; Markides & Eschbach, 2011; Shor & Roelfs, 2021; Zheng & Yu, 2022). These mortality gaps remained after extensive adjustment for individual-level characteristics and neighborhood residence, suggesting that these observed differences cannot be attributed to differences in sociodemographic or residential characteristics alone. Across all specifications, our analysis showed consistently larger mortality advantage among non-citizens, with significantly shorter duration of US residence, than naturalized citizens.

Second, we found that NSC explained modest shares of the mortality gaps between immigrant groups and their US-born counterparts, in paradoxical ways. For naturalized citizens, living in less cohesive neighborhoods explained just 2.63% of their lower mortality relative to US-born counterparts. Other mechanisms – such as differentials in health behaviors, other forms of social capital through networks beyond NSC, and residual selective migration effects – likely account for most of this group’s advantage (Abraído-Lanza et al., 1999; Aldridge et al., 2018; Palloni & Arias, 2004). Notably, however, the contribution of NSC to naturalized citizens’ advantage is predicated on experiencing *higher* mortality at higher NSC, as consistently shown in our marginal predicted mortality and CDE estimates across NSC levels, and thus a salubrious contribution of their lower NSC scores towards their mortality advantage relative to the US-born. This finding may reflect effects of assimilation rather than social cohesion (Antecol & Bedard, 2006; Osypuk et al., 2010): naturalized citizens reporting high cohesion in their neighborhoods are likely more integrated into the social context of those neighborhoods, reflecting their own greater assimilation and its cumulative health costs, including effects of negative acculturation and prolonged experience of socioeconomic disadvantage since US arrival (Riosmena et al., 2015).

Third, for non-citizens, living in less cohesive neighborhoods appeared to *suppress*, rather than explain, 1.75% of their lower mortality compared to their US-born counterparts. In other words, lower NSC among non-citizens appeared to increase their mortality and thus erode (a small portion of) their mortality advantage. This pattern, so-called inconsistent mediation or statistical suppression, occurs when the direct and indirect effects operate in opposite directions (MacKinnon et al., 2000, 2007) and has been observed in other mechanistic studies of acculturation and health among immigrants (Needham et al., 2018; Nianogo et al., 2024). Our CDE estimates suggest that, as an intervention target, improving neighborhood cohesion among non-citizens may confer meaningful mortality protections, with non-citizens’ mortality most reduced at highest cohesion. Insofar as non-citizens report highest cohesion among their co-ethnics, the salubrious effect of cohesion among them partly reflects their neighborhoods’ nature as ethnic enclaves, in which case targeting cohesion improvement to immigrant enclaves may have survival benefits, especially early on post-arrival before the effects of negative acculturation and disadvantage accumulate. This is implied by the results among naturalized citizens who have been in the US longer and whose mortality rises with higher cohesion.

Our findings raise empirical and normative questions regarding the nature of the mortality gap between immigrants and the US-born and how it should be addressed. Immigrants experience persistently lower mortality despite exposure to structural disadvantage, systemic exclusion, and anti-immigrant hostility in the US (Acevedo-Garcia et al., 2021; Asad & Clair, 2018; Castañeda et al., 2015; Hall et al., 2025; Nwankwo & Sudhinaraset, 2025; Perreira & Pedroza, 2019). Treating this differential in mortality as an inequity to be eliminated risks tacitly endorsing greater immigrant mortality or, alternatively, prioritizing reductions in US-born mortality, a framing that dismisses the disproportionate disadvantages immigrants continue to face. Our analysis suggests that the contributions of NSC to immigrants’ mortality is complex and varies meaningfully by immigrant group, level of cohesion, and potentially timing of experience post-arrival. Appropriate interventions should therefore attune to these sources of heterogeneity and aim to preserve each group’s health capital and address the structural conditions that threaten it. Finally, we estimate absolute and relative measures of these mortality gaps; both scales imply different judgements on what constitutes progress (Asada, 2010; Kjellsson et al., 2015). An intervention that reduces mortality by an equal absolute amount across groups would leave the rate differences unchanged but widen the relative gaps, whereas equiproportional reduction (for each group relative to their baseline) would preserve the ratio while narrowing the difference. Monitoring the health impacts of changes in neighborhood cohesion, and other health-related determinants, across immigrant groups requires attention to these considerations and careful interpretation of what changes mean for immigrant health inequalities.

Our findings should be interpreted in light of the following limitations. First, with observational data, we cannot rule out residual unmeasured confounding as potentially driving our estimated immigration-mortality, immigration-NSC, and NSC-mortality associations. Our broad set of covariates make this unlikely by controlling for major drivers of immigration status post-arrival and predictors of residential self-selection. However, residual confounding, including due to unmeasured differences in health status, social preferences, and finer legal status and ancestral background (Asad & Rosen, 2019; Viruell-Fuentes et al., 2012), may still be at play. As these confounders correlate with our controls, their impacts should be limited. Second, the NSC scale used in the NHIS may not capture neighborhood social processes across all cultural and legal context, particularly among non-citizens which is a highly heterogenous group. The NHIS unfortunately neither collects data on finer legal status nor on the composition of residential neighborhoods, limiting our ability to examine and explain NSC-mortality effects at deeper levels. Lastly, since NSC was only measured in survey years 2013-2018 and mortality was only available until 2019, we only observe how immigration status and NSC are related to short-term (5-year) mortality. Our estimates thus cannot speak to longer-term mortality effects.

## Conclusion

This study contributes further evidence towards nuanced understanding of immigrants’ mortality and the role their social environments play. We analyzed mortality and perceived NSC across non-citizens and naturalized citizens, relative to their US-born counterparts. With this classification, we attempted to capture the nature of immigration status as a marker of social position, and the policy-relevant differences citizenship entails in access to social, economic, political, and residential health-related resources (De Trinidad Young et al., 2018; Khuu et al., 2025). Our results suggest that cohesive neighborhood environments, although underlie modest shares of immigrants’ short-term mortality, still represent a meaningful determinant of survival, especially for non-citizens who are yet to endure the cumulative health costs of acculturation and assimilation. Policies that generate fear, instability, and social fragmentation within immigrant communities, in particular among undocumented and other vulnerable non-citizens, risk degrading the very social environments our findings identify as protective (Hall et al., 2025). Preserving the social conditions that sustain immigrants’ health capital is not only a matter of equity but a cost-effective public health strategy. Future research should continue to examine the structural and social pathways through which neighborhoods shape immigrant health, with particular attention to the role of finer legal status and enforcement repercussions.

## Data Availability

Study data is available through IPUMS Health Surveys

https://www.ipums.org/projects/ipums-health-surveys/d070.V8.1

## Generative AI Disclosure

ChatGPT 6.0 (OpenAI, February 2026) helped improve efficiency and user options for mediation code. No AI tools were used for any other content in this paper.

## CRediT Statement

***JM***: Conceptualization, Formal analysis, Investigation, Methodology, Validation, Visualization, Writing – Original Draft, Reviewing, and Editing; ***MH***: Conceptualization, Data Curation, Formal Analysis, Investigation, Methodology, Project Administration, Resources, Software, Supervision, Validation, Writing – Original Draft, Reviewing, and Editing.

## Appendix

**Figure A1:**
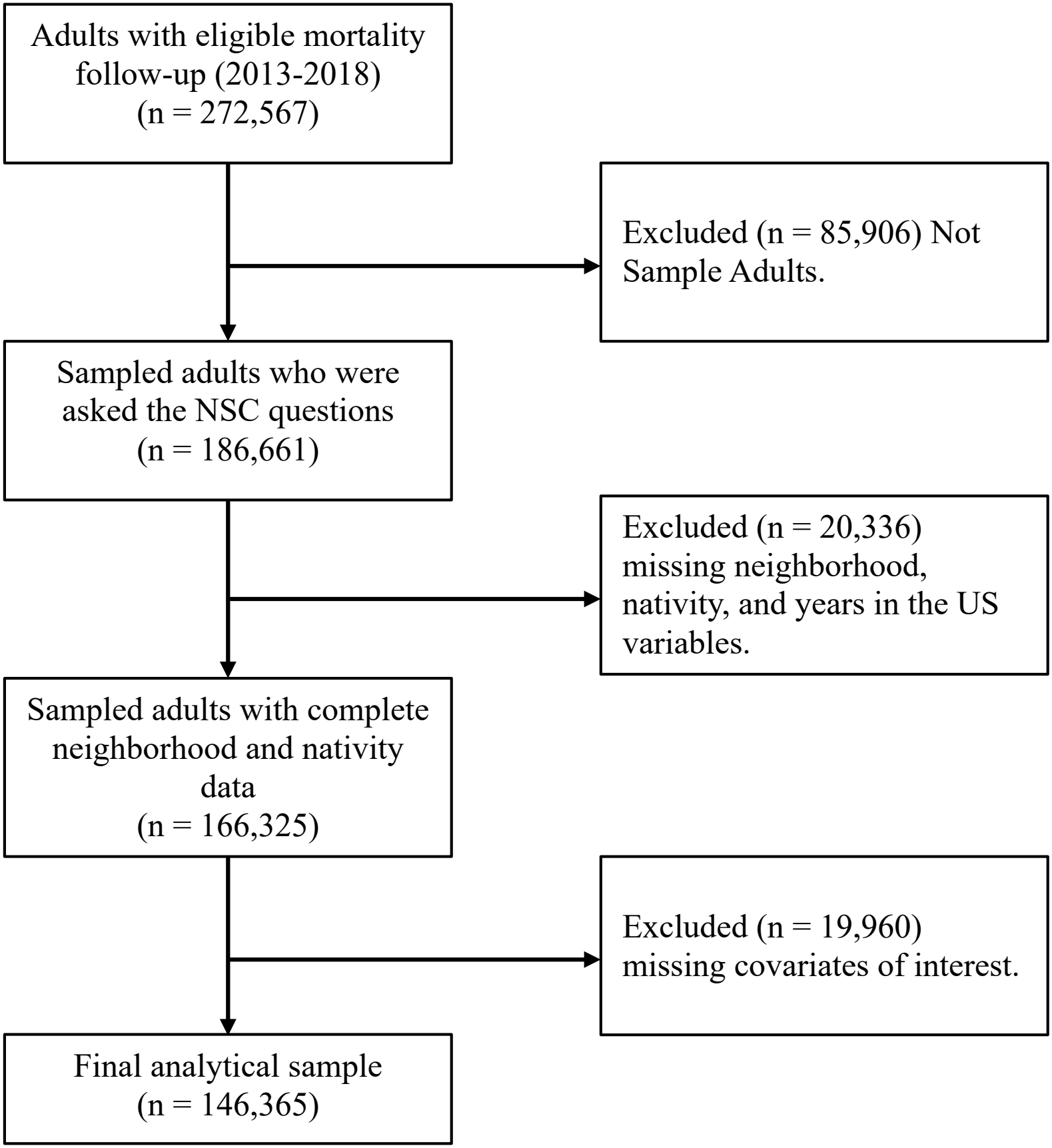
Flowchart of Sample Selection.

**Table A1:** Adjusted associations of mortality, immigration status, and neighborhood social cohesion among men, National Health Interview Survey 2013-2018.

| **Immigration Status** | **Model 1** |  | **Model 2** |  | **Model 3** |  | **Model 4** |  |
|---|---|---|---|---|---|---|---|---|
| ***Panel A: Mortality Rate Differences*** | *MRD* | 95% CI | *MRD* | 95% CI | *MRD* | 95% CI | *MRD* | 95% CI |
| US-Born (ref.) | ref | ref | ref | ref | Ref | ref | Ref | ref |
| Naturalized | -2.82** | [-4.44, -1.19] | -2.37** | [-4.09, -0.64] | -2.42** | [-4.14, -0.69] | -2.28*<sup>a</sup> | [-4.04, -0.52] |
| Non-Citizen | -3.15** | [-5.49, -0.80] | -2.77* | [-5.18, -0.36] | -2.90* | [-5.26, -0.54] | -3.13** <sup>a</sup> | [-5.47, -0.79] |
| NSC (1 SD) |  |  |  |  | -0.07 | [-0.53, 0.38] |  |  |
| NSC (1 SD) among US Born |  |  |  |  |  |  | -0.10 | [-0.61, 0.40] |
| NSC (1 SD) among Naturalized |  |  |  |  |  |  | 0.91 | [-0.53, 2.36] |
| NSC (1 SD) among Non-Citizens |  |  |  |  |  |  | -1.06 | [-2.37, 0.25] |
| ***Panel B: Mortality Rate Ratios*** | *MRR* | 95% CI | *MRR* | 95% CI | *MRR* | 95% CI | *MRR* | 95% CI |
| US-Born (ref.) | ref | ref | ref | ref | ref | ref | ref | ref |
| Naturalized | 0.71** | [0.57, 0.89] | 0.76* | [0.61, 0.95] | 0.76* | [0.60, 0.95] | 0.76*<sup>a</sup> | [0.60, 0.95] |
| Non-Citizen | 0.68* | [0.48, 0.96] | 0.72<sup>†</sup> | [0.51, 1.00] | 0.71* | [0.51, 0.99] | 0.68*<sup>a</sup> | [0.48, 0.96] |
| NSC (1 SD) |  |  |  |  | 0.99 | [0.95, 1.04] |  |  |
| NSC (1 SD) among US Born |  |  |  |  |  |  | 0.99 | [0.94, 1.04] |
| NSC (1 SD) among Naturalized |  |  |  |  |  |  | 1.13 | [0.94, 1.36] |
| NSC (1 SD) among Non-Citizens |  |  |  |  |  |  | 0.85 | [0.70, 1.04] |
| ***Controls*** |  |  |  |  |  |  |  |  |
| Year Fixed Effects | Yes |  | Yes |  | Yes |  | Yes |  |
| Demographics | Yes |  | Yes |  | Yes |  | Yes |  |
| Socioeconomic | Yes |  | Yes |  | Yes |  | Yes |  |
| Medical Conditions |  |  | Yes |  | Yes |  | Yes |  |
| Years in Neighborhood |  |  |  |  | Yes |  | Yes |  |

<sup>†</sup>p<0.1; \*p < .05; \*\*p < .01; \*\*\*p < .001
MRD = Mortality Rate Difference; MRR = Mortality Rate Ratio; CI = Confidence Interval; NSC = Neighborhood Social Cohesion; SD = Standard Deviation
*Notes:* Estimates are derived from Poisson regression models with person-time offsets. MRDs (Panel A) are expressed as deaths per 1,000 person-years; MRRs (Panel B) are exponentiated coefficients
Demographics include age, sex, race/ethnicity, language of interview, and household size. Socioeconomic status includes education, household income, and employment status. Medical conditions include self-reported diagnosed chronic conditions (e.g., diabetes, cancer, asthma, hypertension, stroke, angina pectoris, heart attack, coronary heart disease, chronic bronchitis, emphysema, other heart conditions, arthritis, rheumatoid arthritis, gout, lupus, and fibromyalgia.)
<sup>a</sup> Marginalized over the interactions and are therefore comparable with estimates from model 1 and model 2

**Table A2:** Adjusted associations of mortality, immigration status, and neighborhood social cohesion among women, National Health Interview Survey 2013-2018.

| **Immigration Status** | **Model 1** |  | **Model 2** |  | **Model 3** |  | **Model 4** |  |
|---|---|---|---|---|---|---|---|---|
| ***Panel A: Mortality Rate Differences*** | *MRD* | 95% CI | *MRD* | 95% CI | *MRD* | 95% CI | *MRD* | 95% CI |
| US-Born (ref.) | ref | ref | ref | ref | ref | ref | ref | ref |
| Naturalized | -2.02** | [-3.25, -0.80] | -1.79** | [-3.09, -0.50] | -1.79** | [-3.09, -0.49] | -1.73**<sup>a</sup> | [-3.06, -0.41] |
| Non-Citizen | -2.89*** | [-4.39, -1.39] | -2.65** | [-4.23, -1.08] | -2.68** | [-4.25, -1.11] | -2.82**<sup>a</sup> | [-4.44, -1.21] |
| NSC (1 SD) |  |  |  |  | -0.15 | [-0.50, 0.20] |  |  |
| NSC (1 SD) among US Born |  |  |  |  |  |  | -0.20 | [-0.58, 0.19] |
| NSC (1 SD) among Naturalized |  |  |  |  |  |  | 0.49 | [-0.56, 1.53] |
| NSC (1 SD) among Non-Citizens |  |  |  |  |  |  | -0.48 | [-1.49, 0.52] |
| ***Panel B: Mortality Rate Ratios*** | *MRR* | 95% CI | *MRR* | 95% CI | *MRR* | 95% CI | *MRR* | 95% CI |
| US-Born (ref.) | ref | ref | ref | ref | ref | ref | ref | ref |
| Naturalized | 0.71** | [0.56, 0.90] | 0.75* | [0.59, 0.95] | 0.75* | [0.59, 0.95] | 0.75**<sup>a</sup> | [0.59, 0.95] |
| Non-Citizen | 0.59** | [0.42, 0.84] | 0.63** | [0.44, 0.88] | 0.62** | [0.44, 0.88] | 0.60**<sup>a</sup> | [0.41, 0.87] |
| NSC (1 SD) |  |  |  |  | 0.98 | [0.93, 1.03] |  |  |
| NSC (1 SD) among US Born |  |  |  |  |  |  | 0.97 | [0.92, 1.03] |
| NSC (1 SD) among Naturalized |  |  |  |  |  |  | 1.13 | [0.93, 1.37] |
| NSC (1 SD) among Non-Citizens |  |  |  |  |  |  | 0.92 | [0.71, 1.18] |
| ***Controls*** |  |  |  |  |  |  |  |  |
| Year Fixed Effects | Yes |  | Yes |  | Yes |  | Yes |  |
| Demographics | Yes |  | Yes |  | Yes |  | Yes |  |
| Socioeconomic | Yes |  | Yes |  | Yes |  | Yes |  |
| Medical Conditions |  |  | Yes |  | Yes |  | Yes |  |
| Years in Neighborhood |  |  |  |  | Yes |  | Yes |  |

<sup>†</sup>p<0.1; \*p < .05; \*\*p < .01; \*\*\*p < .001
MRD = Mortality Rate Difference; MRR = Mortality Rate Ratio; CI = Confidence Interval; NSC = Neighborhood Social Cohesion; SD = Standard Deviation
*Notes:* Estimates are derived from Poisson regression models with person-time offsets. MRDs (Panel A) are expressed as deaths per 1,000 person-years; MRRs (Panel B) are exponentiated coefficients
Demographics include age, sex, race/ethnicity, language of interview, and household size. Socioeconomic status includes education, household income, and employment status. Medical conditions include self-reported diagnosed chronic conditions (e.g., diabetes, cancer, asthma, hypertension, stroke, angina pectoris, heart attack, coronary heart disease, chronic bronchitis, emphysema, other heart conditions, arthritis, rheumatoid arthritis, gout, lupus, and fibromyalgia.)
<sup>a</sup> Marginalized over the interactions and are therefore comparable with estimates from model 1 and model 2

**Table A3:**
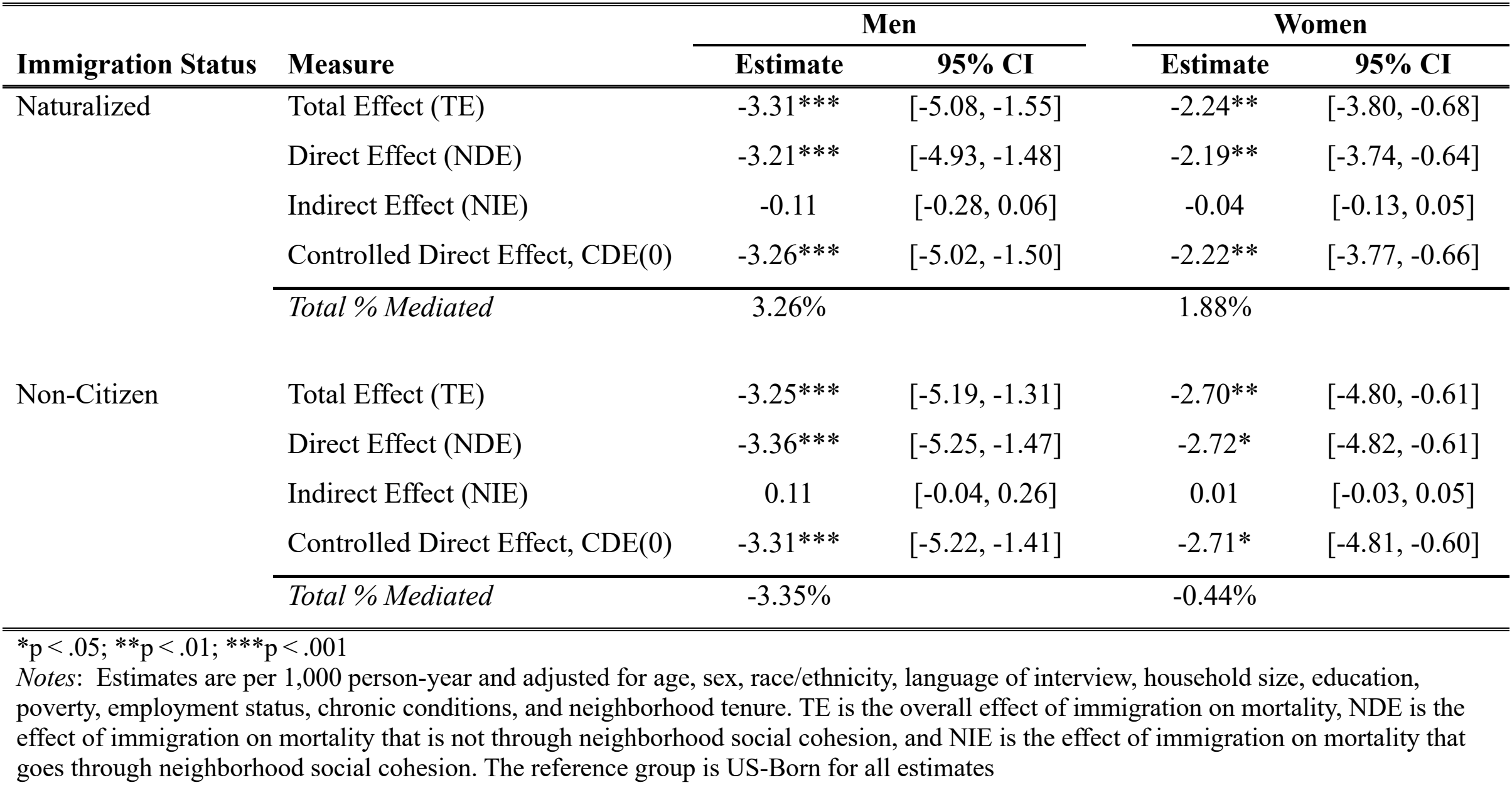
Estimates of mediation of immigration-mortality associations via neighborhood social cohesion, stratified by sex, National Health Interview Survey 2013-2018.

